# Kidney abnormalities among adults with newly diagnosed tuberculosis in eastern Nepal: a cross-sectional study

**DOI:** 10.64898/2026.12.04.26369657

**Authors:** Khem Raj Sharma, Ananda Chapagain, Sanjib Kumar Sharma, Anup Ghimire, Sairil Pokharel, Vijay Kumar Khanal, Gavin Dreyer, Saurabh Choudhary, M M Yaqoob

## Abstract

**Background:** Tuberculosis (TB) and kidney disease intersect through shared cardiometabolic, nutritional and social determinants, while TB may itself involve the kidney. Evidence on kidney abnormalities among people receiving TB care in low- and middle-income settings remains limited.

**Methods:** A cross-sectional study was conducted among adults aged ≥18 years with newly diagnosed TB attending DOTS centres in Sunsari District, eastern Nepal. The estimated Glomerular filtration rate (eGFR) was calculated using the 2021 Chronic Kidney Disease Epidemiology Collaboration (CKD-EPI) creatinine equation. The primary outcome was kidney abnormality, defined as eGFR <60 mL/min/1.73 m^2^ and/or urinary albumin-to-creatinine ratio (uACR) ≥30 mg/g. Robust Poisson regression was used to estimate adjusted prevalence ratios (aPRs).

**Results:** Among 663 participants, 149 (22.5%, 95% CI 19.5–25.8%) had albuminuria and 38 (5.7%, 95% CI 4.2–7.8%) had eGFR <60 mL/min/1.73 m^2^. Overall, 167 (25.2%, 95% CI 22.0– 28.6%) had kidney abnormality. Of the 149 participants with albuminuria, 129 (86.6%) had preserved eGFR. Kidney abnormality was independently associated with age ≥60 years (aPR 1.84, 95% CI 1.43–2.38), no formal schooling (1.49, 1.16–1.92), diabetes (1.67, 1.14–2.44), BMI <23 kg/m^2^ (1.64, 1.09–2.48), and random glucose ≥200 mg/dL (1.80, 1.20–2.70).

**Conclusions:** Kidney abnormalities were common among adults receiving TB care, with albuminuria substantially more frequent than reduced eGFR and usually occurring despite preserved filtration. These findings support consideration of integrated kidney and cardiometabolic risk assessment in TB services, followed by repeat testing when abnormalities are detected.

## Introduction

Tuberculosis (TB) remains a major global health problem with an incidence rate of 131 per 100,000 people. The burden of TB is concentrated in low- and middle-income countries like Nepal, demonstrated by the official addition of Nepal to the WHO high TB burden country list. [1,2] At the same time, chronic kidney disease (CKD) and cardiometabolic conditions are increasingly important causes of morbidity and mortality in these settings. [3]

The relationship between TB and kidney disease is complex and potentially bidirectional. People with advanced kidney disease may have increased susceptibility to TB because of impaired immunity and comorbidity. [4] Conversely, Mycobacterium tuberculosis infection may involve the urinary tract or kidney and may be associated with immune-mediated renal disease. [5] Renal dysfunction may also complicate TB treatment, although treatment-related kidney injury is distinct from renal abnormalities present at or around TB diagnosis. [6]

Kidney abnormalities may be missed when assessment relies only on serum creatinine or estimated glomerular filtration rate (eGFR). Currently, Kidney Disease: Improving Global Outcomes (KDIGO) guidance recommends assessment using both GFR and urine albumin and emphasizes repeat testing after an incidental abnormal result because chronicity of at least three months is required to establish CKD. [7] The 2021 CKD-EPI creatinine equation provides a race-free approach to eGFR estimation. [8]

Nepal has documented a substantial community burden of CKD. [9] However, evidence describing kidney abnormalities among adults receiving TB care remains limited. We therefore assessed the prevalence and pattern of kidney abnormalities among adults newly diagnosed with TB in Sunsari District, eastern Nepal, and examined sociodemographic and clinical factors associated with the composite kidney abnormality outcome.

## Materials and Methods

### Study design and setting

This was a cross-sectional study conducted through Directly Observed Therapy, Short-course (DOTS) centres in Sunsari District, eastern Nepal. Participants were recruited from October 2018 to September 2019.

### Participants and sample size

Adults aged ≥18 years with newly diagnosed TB attending participating DOTS centres were eligible. The sample size was calculated using an anticipated CKD prevalence of 13.4% from a systematic review and meta-analysis by Hill et al., a 95% confidence level and 20% relative precision. [10] The resulting minimum sample size was 621; allowing 5% for non-response gave approximately 653 participants. A total of 663 eligible adults were included in the analysis.

### TB diagnosis and data collection

TB diagnosis followed the diagnostic practices of Nepal’s National Tuberculosis Control Program during the study period (2018–2019). Pulmonary TB diagnosis could incorporate sputum smear microscopy and chest radiography, while molecular testing with Xpert MTB/RIF and culture/drug susceptibility testing were available within the national diagnostic network according to clinical indication and service availability. [11] The study did not attribute a single diagnostic test to all participants as information on the exact diagnostic test used for each participant to distinguish bacteriologically confirmed from clinically diagnosed TB was not available. Data were collected using a structured questionnaire, interview, physical examination and laboratory investigations.

### Laboratory measurements

Venous blood and spot urine samples were collected from all participants at the time of enrollment. Serum and urine creatinine were measured using a Beckman-Coulter Synchron CX5 automated analyzer (Beckman Coulter Inc., Brea, CA, USA) utilizing the modified kinetic rate Jaffé method according to the manufacturer’s standard protocols. (12) To account for potential non-creatinine chromogen interference typical of the alkaline picrate reaction, the assay was calibrated against an Isotope Dilution Mass Spectrometry (IDMS)-traceable reference standard. [13]

Urine microalbumin was quantified using the immunoturbidimetric method on the same automated platform. The urinary albumin-to-creatinine ratio (uACR) was calculated by dividing the urine albumin concentration by the urine creatinine concentration and expressed in milligrams per gram (mg/g). Microalbuminuria was defined as a uACR between 30 and 300 mg/g, and macroalbuminuria was defined as a uACR >300 mg/g. [7]

The estimated glomerular filtration rate (eGFR) was calculated using the Chronic Kidney Disease Epidemiology Collaboration (CKD-EPI) 2021 creatinine equation without the race coefficient. [8] Chronic Kidney Disease (CKD) was defined as an eGFR <60 mL/min/1.73 m^2^ and/or a uACR ≥30 mg/g based on the KDIGO guidelines. [7] All laboratory assays were performed in a reference laboratory in Nepal under strict internal quality control guidelines.

### Blood pressure and clinical variables

Blood pressure was measured according to the recommended procedure in the Seventh Report of the Joint National Committee on Prevention, Detection, Evaluation, and Treatment of High Blood Pressure (JNC-7). [14] Hypertension was defined as systolic blood pressure ≥140 mmHg and/or diastolic blood pressure ≥90 mmHg. JNC-7 categories were normal (<120/<80 mmHg), prehypertension (120–139 or 80–89 mmHg), stage 1 hypertension (140–159 or 90–99 mmHg), and stage 2 hypertension (≥160 or ≥100 mmHg). When systolic and diastolic measurements fell into different categories, the higher category was assigned.

Diabetes was identified based on available documents. Random glucose ≥200 mg/dL was evaluated as hyperglycaemia and was not considered diagnostic of new diabetes in the absence of confirmatory testing. [15] HIV status was also assessed.

### Outcome definition

The primary outcome was kidney abnormality, defined as eGFR <60 mL/min/1.73 m^2^ and/or uACR ≥30 mg/g. This operational definition identifies evidence of kidney abnormality but does not establish CKD because chronicity was not assessed. KDIGO recommends repeat testing following incidental detection of elevated ACR or reduced eGFR and states that chronicity should not be assumed from a single abnormal measurement. [7]

### Statistical analysis

Categorical variables were summarized using frequencies and percentages; continuous variables were summarized using means and standard deviations. Prevalence estimates were accompanied by 95% confidence intervals. Pearson chi-square tests were used for exploratory bivariate comparisons. Because the primary outcome was common (25.2%), robust Poisson regression with a log link was used to estimate adjusted prevalence ratios (aPRs) and 95% confidence intervals. [16] The final model included age ≥60 years, no formal schooling, diabetes, BMI <23 kg/m^2^, hypertension, and random glucose ≥200 mg/dL. These variables were selected a priori on clinical and epidemiological grounds as potential determinants or markers of kidney abnormality. Diabetes and random glucose were retained together because participant-level assessment showed no problematic multicollinearity.

Binary logistic regression was used as a sensitivity analysis and reported as adjusted odds ratios (aORs). Missing data were absent for the variables included in the primary model. Statistical tests were two-sided with p<0.05 considered statistically significant. The study was reported with reference to the STROBE recommendations for cross-sectional studies. [17]

### Ethical approval

Written informed consent was obtained from participants. The study received ethical approval from the Nepal Health Research Council (NHRC registration no. 437/2018; ethical approval reference no. 652) and BP Koirala Institute of Health Sciences (Ref no: 07/075/076-IRC, and code no: IRC/1251/018).

## Results

### Participant characteristics (Table 1)

The analysis included 663 adults with newly diagnosed TB. Mean age was 42.8±17.9 years and 377 (56.9%) were male. Overall, 182 (27.5%) had no formal schooling, 545 (82.2%) had BMI <23 kg/m^2^, and 44 (6.6%) had previously known diabetes. Using the JNC-7 definition, 73 (11.0%) had hypertension. Eighteen participants without previous history of diabetes had random glucose ≥200 mg/dL. HIV infection was recorded in 11 (1.7%) participants. Thirteen (2.0%) reported previously known CKD.

**Table 1.** Selected characteristics of adults with newly diagnosed TB (n=663)

| **Characteristic** | **Category/summary** | **n (%) or mean ± SD** |
|---|---|---|
| Age | Mean ± SD, years | 42.8 ± 17.9 |
|  | <40 years | 310 (46.8) |
|  | 40–59 years | 211 (31.8) |
|  | ≥60 years | 142 (21.4) |
| Sex | Male | 377 (56.9) |
|  | Female | 286 (43.1) |
| Education | No formal schooling | 182 (27.5) |
|  | Primary | 176 (26.5) |
|  | Secondary | 91 (13.7) |
|  | Higher secondary | 144 (21.7) |
|  | Graduate/postgraduate | 66 (10.0) |
| BMI | Mean ± SD, kg/m<sup>2</sup> | 20.2 ± 3.3 |
|  | <23 kg/m<sup>2</sup> | 545 (82.2) |
| Blood pressure | Mean SBP ± SD, mmHg | 117.1 ± 14.9 |
|  | Mean DBP ± SD, mmHg | 75.4 ± 10.4 |
|  | JNC-7 hypertension | 73 (11.0) |
|  | Stage 1 hypertension | 44 (6.6) |
|  | Stage 2 hypertension | 29 (4.4) |
| Diabetes | Previously known diabetes | 44 (6.6) |
| Random glucose | ≥200 mg/dL | 32 (4.8) |
| HIV | Positive | 11 (1.7) |
| Known CKD | Previously known CKD | 13 (2.0) |

### Pattern of kidney abnormalities (Table 2 & 3)

Albuminuria was the most frequent kidney abnormality. Overall, 149/663 participants had uACR ≥30 mg/g (22.5%, 95% CI 19.5–25.8%), including 115 (17.3%) with A2 and 34 (5.1%) with A3 albuminuria. Of the 663 participants, 38(5.7%, 95% CI 4.2–7.8%) had eGFR <60 mL/min/1.73 m^2^. The eGFR distribution was G1 455 (68.6%), G2 170 (25.6%), G3a 17 (2.6%), G3b 9 (1.4%), G4 4 (0.6%), and G5 8 (1.2%).

**Table 2.** Kidney parameters at the time of assessment.

| **Measure** | **Category** | **n (%)** |
|---|---|---|
| uACR | A1: <30 mg/g | 514 (77.5) |
|  | A2: 30–300 mg/g | 115 (17.3) |
|  | A3: >300 mg/g | 34 (5.1) |
| eGFR | G1: ≥90 | 455 (68.6) |
|  | G2: 60–89 | 170 (25.6) |
|  | G3a: 45–59 | 17 (2.6) |
|  | G3b: 30–44 | 9 (1.4) |
|  | G4: 15–29 | 4 (0.6) |
|  | G5: <15 | 8 (1.2) |

The composite kidney abnormality outcome was present in 167/663 participants (25.2%, 95% CI 22.0–28.6%). 129/663 (19.5%) had albuminuria with preserved eGFR, 18/663 (2.7%) had reduced eGFR without albuminuria, and 20/663 (3.0%) had both abnormalities. Thus, 129/149 (86.6%, 95% CI 80.2–91.1%) of participants with albuminuria had preserved eGFR.

**Table 3.** Cross-classification of eGFR and albuminuria (n=663)

| **eGFR / uACR** | **uACR <30 mg/g** | **uACR ≥30 mg/g** | **Total** |
|---|---|---|---|
| eGFR ≥60 | 496 | 129 | 625 |
| eGFR <60 | 18 | 20 | 38 |
| Total | 514 | 149 | 663 |

### Factors associated with kidney abnormality

In the adjusted robust Poisson model, kidney abnormality was associated with age ≥60 years, no formal schooling, diabetes, BMI <23 kg/m^2^ and random glucose ≥200 mg/dL. JNC-7 hypertension had an aPR of 1.34 (95% CI 0.98–1.84; p=0.070).

**Table 4.** Factors associated with kidney abnormality: adjusted robust Poisson regression.

| **Factor** | **Reference** | **aPR (95% CI)** | **p-value** |
|---|---|---|---|
| Age ≥60 years | <60 years | 1.84 (1.43–2.38) | <0.001 |
| No formal schooling | Formal schooling | 1.49 (1.16–1.92) | 0.002 |
| Diabetes | No diabetes | 1.67 (1.14–2.44) | 0.008 |
| BMI <23 kg/m<sup>2</sup> | ≥23 kg/m<sup>2</sup> | 1.64 (1.09–2.48) | 0.019 |
| JNC-7 hypertension | No hypertension | 1.34 (0.98–1.84) | 0.070 |
| Random glucose ≥200 mg/dL | <200 mg/dL | 1.80 (1.20–2.70) | 0.004 |

The logistic regression sensitivity analysis was directionally consistent with the primary model. Because the outcome prevalence was 25.2%, odds ratios were not interpreted as prevalence ratios.

## Discussion

### Principal findings

This study found a substantial burden of kidney abnormality among adults receiving TB care in eastern Nepal. This is similar to a robust clinical investigation evaluating kidney function among adults diagnosed with tuberculosis, which revealed that approximately 33% (one-third) of patients presenting for drug-susceptible TB care have concurrent kidney dysfunction or acute renal abnormalities prior to or at the start of treatment. The authors in that research emphasize that monitoring kidney function must become routine before initiating anti-TB regimens due to this substantial baseline burden. [18] One quarter of participants in our study had evidence of kidney abnormality, with albuminuria far more common than reduced eGFR. Most participants with albuminuria had preserved eGFR. These findings demonstrate the additional information provided by urine albumin assessment beyond serum creatinine/eGFR alone.

### Interpretation of albuminuria and CKD

The 22.5% prevalence of albuminuria should not be interpreted as a 22.5% prevalence of CKD. The study was cross-sectional and kidney measurements were obtained at a single time point. KDIGO recommends repeat testing after incidental detection of elevated ACR or low eGFR and states that chronicity should not be assumed from a single abnormal measurement. [7] Acute illness, transient albuminuria and other short-term factors may contribute to some observed abnormalities.

The finding that 86.6% of participants with albuminuria had preserved eGFR is clinically important. If assessment had relied only on eGFR, most albuminuric abnormalities identified in this cohort would have been missed. The definitive KDIGO matrix maps out how early CKD (Stages G1 and G2) inherently encompasses patients with elevated urinary albumin excretion alongside preserved filtration capacity (eGFR ≥60 to >90 mL/min/1.73 m^2^). [7] This supports consideration of urine albumin assessment in TB-care populations when feasible, although implementation should be evaluated prospectively for diagnostic yield, cost, workload and equity.

### TB, cardiometabolic risk and kidney health

The associations with age, diabetes and hyperglycaemia are biologically plausible and consistent with the broader relationship between TB, metabolic disease and kidney risk. [19] The finding that 18 participants without previously known diabetes had random glucose ≥200 mg/dL is noteworthy, but a single random glucose value does not establish diabetes in an asymptomatic individual. These participants should be regarded as having hyperglycaemia requiring confirmatory assessment rather than newly diagnosed diabetes.

BMI <23 kg/m^2^ was associated with kidney abnormality. In this population, BMI below 23 encompasses both underweight and normal-weight individuals and may partly reflect nutritional status, TB-related weight loss, inflammation or reduced muscle mass. It should therefore not be interpreted as evidence that higher BMI is protective as identified by other studies. [20.21]

Hypertension was not statistically significant after multivariable adjustment (aPR 1.34, 95% CI 0.98–1.84). The point estimate remains compatible with a clinically relevant association, but the confidence interval includes the null. However, studies worldwide have shown associations between blood pressure and kidney disease. [22,23]

### Public-health implications

TB services may provide a pragmatic point for integrated identification of kidney and cardiometabolic risk. A feasible pathway could include BP and diabetes assessment together with serum creatinine/eGFR and, where resources permit, urine ACR, followed by repeat testing of abnormalities and linkage to appropriate care. A study done in Nepal highlights how TB services serve as a practical operational point to simultaneously address cardiometabolic risk and renal deterioration using accessible metrics (blood pressure, glucose, and serum creatinine). [24] Such integration should be evaluated rather than assumed to be cost-effective or feasible in all TB programs.

## Strengths and limitations

Strengths include the relatively large district-level sample, recruitment through TB-care services, complete data for the primary analysis variables, use of the race-free 2021 CKD-EPI equation, and inclusion of albuminuria rather than relying on eGFR alone. The participant-level dataset also permitted independent verification of the principal kidney outcome and regression results.

Several limitations require consideration. First, the cross-sectional design prevents assessment of temporal sequence and does not establish CKD chronicity. Second, participants were recruited from TB-care services in one district, which may limit generalizability. Third, the dataset does not contain sufficient participant-level information to reconstruct the exact TB diagnostic test used for every participant or distinguish bacteriologically confirmed from clinically diagnosed TB. Fourth, laboratory records available in the dataset do not contain all assay-specific quality-control or calibration details. Fifth, the study does not provide longitudinal renal outcomes or treatment-related kidney injury data. Sixth, BMI <23 is a broad exposure category and may reflect nutritional and illness-related factors. Finally, the study cannot establish that TB caused the observed kidney abnormalities.

## Conclusions

Kidney abnormalities were common among adults with newly diagnosed TB in eastern Nepal, with albuminuria substantially more frequent than reduced eGFR and most albuminuric abnormalities occurring despite preserved filtration. Older age, no formal schooling, diabetes, BMI <23 kg/m^2^ and random glucose ≥200 mg/dL were independently associated with kidney abnormality. JNC-7 hypertension showed a positive but statistically imprecise association. TB-care encounters may offer an opportunity to identify kidney and cardiometabolic risk, particularly where integrated testing is feasible. However, the observed abnormalities represent single-time-point findings rather than confirmed CKD; repeat testing is required to establish chronicity.

## Data Availability

The de-identified data has been uploaded as excel sheets in the file upload section as "Supporting information - dataset". (S1 - dataset)

## Acknowledgements

The authors would like to thank National Tuberculosis Centre, Nepal and its various centers for providing access to the DOTS registers. The authors are indebted to the TB patients of Sunsari District for their whole-hearted cooperation in this research.

